# Are we there yet: Equitable access to primary health care

**DOI:** 10.64898/2026.12.04.26369665

**Authors:** Melina Gattellari, Gemma Ma, Jeanette E Ward

## Abstract

**Introduction:** A functional, primary health care system reduces demands on hospital services, with equitable access across socio-economic strata and geographical location a barometer of optimal delivery.

**Aim:** To determine access to functional primary health care across Australia at the Statistical Area Level 3 (SA3).

**Methods:** We used the age-standardised measure of total potentially preventable hospitalisations per 100,000 (ASR PPH) for the most recent publicly available year (23/24FY), calculating national distribution, median and range of values at SA3. We examined decile distribution by jurisdiction and by geographic remoteness. We used estimated resident population data to calculate the number of people faced with the poorest overall primary health care (deciles 9 and 10).

**Results:** ASR PPHs for 327 national SA3s ranged from 1548 per 100,000 persons (indicating the best-functioning primary health care) to 9690 per 100,000 (indicating the poorest functioning) which was more than six times the achieved best value. The national distribution was highly skewed. Jurisdictional distribution was significantly different (Kruskal-Wallis χ^2^_(7_=102.99. p<0.0001). Four of the seven SA3s in the NT had ASR PPH values placing them in the tenth (worst) national decile. When ranked into decile, 3.7 million people lived in the lowest two deciles. The distribution of decile rank scores also differed significantly by geographical remoteness (Kruskal-Wallis χ^2^_(3)_=51.88. p<0.0001).

**Discussion:** The highly skewed distribution of ASR PPH reveals where inequity exists within the national health system. We invite greater scrutiny of Commonwealth responsibility for accessible and functional primary health care, with greater emphasis on improving access for people in remote areas. Reform is required to reduce preventable demand on overstretched hospitals managed by states and territories. The 2026-2031 NHRA Addendum assigns accountability for such reform to the Commonwealth.

## Introduction

An independent mid-term review completed in March 2023 of the five-year 2020-2025 National Health Reform Agreement (NHRA) Addendum in place at that time heard that the NHRA did not operate as a health system agreement but as a much narrower *‘technical hospital financing agreement’*.^1^ Attention was also drawn to the foundations of a sustainable health care system in which access to a primary layer of health care would prevent unnecessary flows of people through to the more expensive tertiary layer of hospital services because individuals had nowhere else to turn. This review further emphasised that the next NHRA should clearly set out *‘… roles and responsibilities, actions and accountabilities of the Parties’.*^1^ In February 2026, negotiations between these Parties secured a 200-page 2026-2031 NHRA Addendum for the next five years which is now in force *’… to make Australia’s hospital and health care system more effective, efficient and equitable’.*^2^ Clause 25 of this Addendum assigns responsibility for system management of primary health care to the Commonwealth government.^2^ Without ongoing scrutiny however, States and Territories will continue to absorb demand in their hospitals if primary health care is under-resourced by the Commonwealth.^3^ Here, we present the most informative metric with which to gauge Commonwealth stewardship of primary health care on the cusp of the current NHRA Addendum.

Since 2005, Metadata Online Registry (METEOR) has acknowledged the age-standardised rate per 100,000 people of hospitalisations classified as potentially preventable hospitalisations (herein ASR PPH) as a trusted systems-level measure to assess the functionality of primary health care.^4,5^ To derive the ASR PH value, 22 specific admission codes are extracted from hospital datasets and converted to a population-based rate. Conceptually, these 22 hospitalisations were selected because each is linked to the quality of care that should have been accessed through the primary level of the health system well before signs and symptoms escalated and required hospitalisation (Box 1).^4,5^ We report here our analyses of the most recent age-standardised ASR PPH rates publicly available for 23/24FY at the level of Statistical Area Level 3 regions across Australia (herein SA3s) through the Australian Institute of Health and Welfare (AIHW). SA3s are non-overlapping geographically defined regions created by the Australian Bureau of Statistics (ABS), with populations between 30,000 to 130,000 residents per SA3. The ASR PPH at SA3 level demonstrates the reality of health care as experienced by the resident local population.^6^

### BOX 1: Hospitalisations considered potentially preventable if primary health care is fully functional (n=22)

| Acute Conditions (n=10) | Deterioration in pre-existing chronic conditions (n=10) |
|---|---|
| • Pneumonia (not vaccine preventable)<br>• Ear, nose and throat infections<br>• Urinary tract infections (incl. pyelonephritis)<br>• Dental Conditions<br>• Perforated/bleeding ulcer<br>• Convulsions and epilepsy<br>• Cellulitis<br>• Eclampsia<br>• Pelvic inflammatory disease<br>• Gangrene | • Asthma<br>• Angina<br>• Congestive cardiac failure<br>• Iron deficiency anaemia<br>• Diabetes complications<br>• Hypertension<br>• COPD<br>• Nutritional deficiencies<br>• Bronchiectasis<br>• Rheumatic heart disease |
| Vaccine preventable conditions (2) |  |
| • Pneumonia and influenza<br>• Other vaccine preventable conditions |  |

## Methods

### Dataset

We utilised a national public dataset from the Australian Institute of Health and Welfare, reporting ASR PPHs at SA3 level for 23/24FY.^7^ This dataset also assigns data for each SA3 on jurisdiction (that is, six States and two Territories), remoteness (that is, four categories, namely: (1) Major Cities (2) Inner Regional (3) Outer Regional and (4) Remote or Very Remote combined) and Estimated Resident Population (ERP).

### Selection criteria

Of the 359 available SA3s, 19 were excluded as these represented populations not defined by geographical residence, including Migratory/Offshore/Shipping zones. Of the remaining 340 SA3s, we removed a further four (Christmas Island, Cocos Islands, Jervis Bay and Norfolk Islands) as these are managed outside conventional jurisdictional responsibilities. Data for nine SA3s were unavailable in the original dataset due to AIHW data suppression rules. While the reasons for non-publication of ASR PPHs for these are not reported by AIHW in detail, Tables S1 and S2 list these SA3s for completeness. Our final sample comprised 327 SA3s.

### Analysis

We first determined the national distribution of ASR PPHs per 100,000 at the SA3 level. Extending earlier methods,^5^ we assigned decile scores to each of the 327 SA3 by rank ordering ASR PPH values in ascending order: a decile score of 1 grouped SA3s with the lowest ASR PPH values (indicating better primary health care system performance) while a decile score of 10 grouped SA3s with the highest ASR PPH values (indicating worst primary health care system performance) to examine the distribution of decile ranks by jurisdiction and by geographic category, using Kruskal-Wallis tests. Because remoteness levels were not equally distributed between jurisdictions, we then visually explored relationships between jurisdiction and geographic category. We calculated the numbers of people within deciles to examine population impact. Descriptive statistics and significance tests were carried out using R version 4.5.0^8^ and graphs were produced using Microsoft Excel and PowerPoint.

### Ethics Statement

Exemption from human research ethics review was confirmed in writing by the Chair of the Sydney Local Health District (Royal Prince Alfred Hospital Zone) Human Research Ethics Committee.

## Results

### National distribution of ASR PPHs

Figure 1 shows the overall distribution in 23/24FY of ASR PPHs for the 327 eligible SA3s. ASR PPHs ranged from the best attainable of 1548 per 100,000 persons to 9690 per 100,000 (indicating the poorest functioning primary health care). Nationally, the median ASR was 2600 per 100,000 (Interquartile range: 2167 to 3068). Distribution was markedly right-skewed (also Figure 1), revealing a long tail of SA3s indicating that these residents have access to particularly poor primary health care. At the extreme, nine SA3s recorded ASR PPH values more than twice the median national ASR PPH value (Table S3).

**Figure 1.**
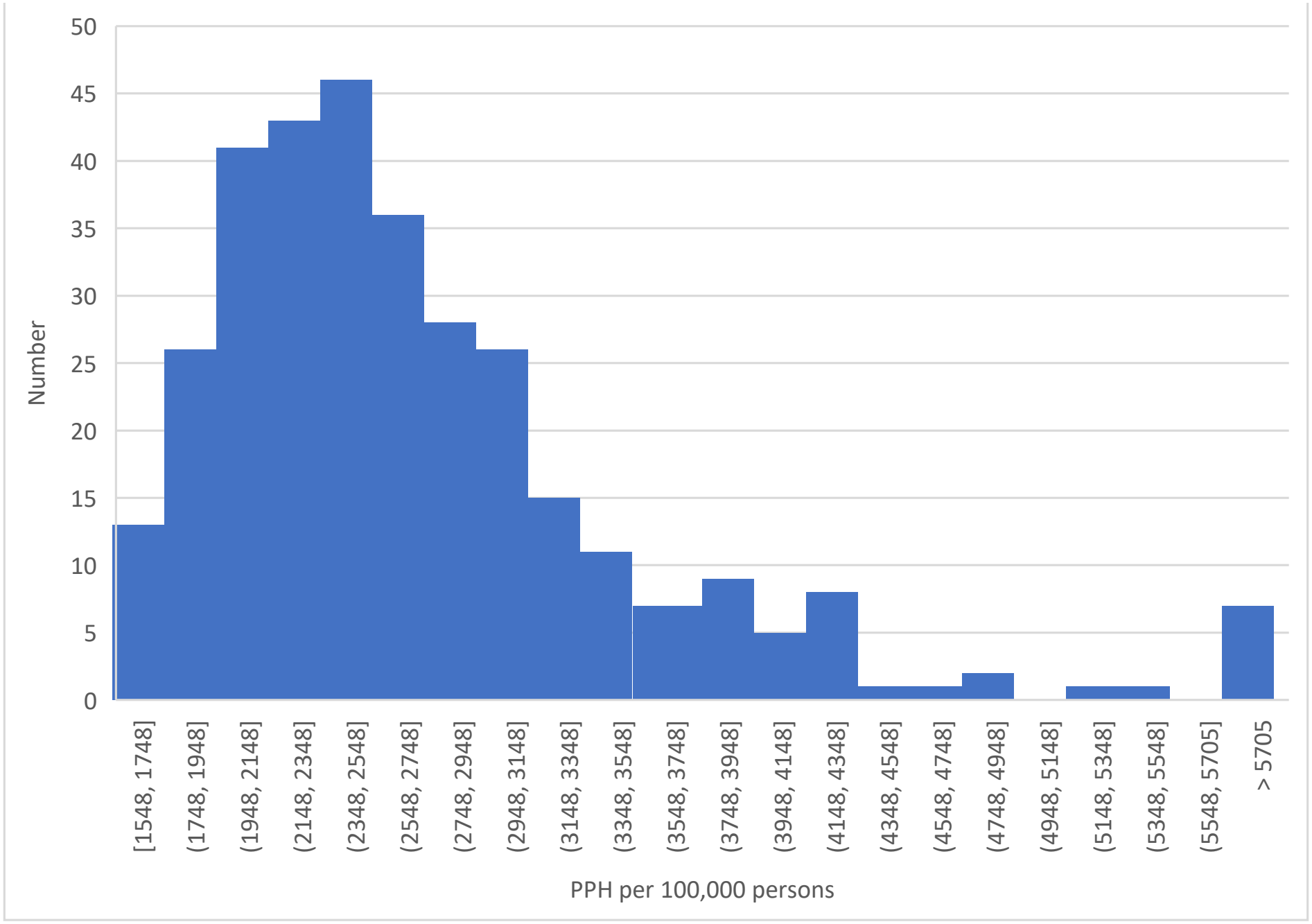
Australia-wide distribution of age-standardised potentially preventable hospitalisation (PPH) rates in FY 2023-2024 per 100,000 persons by Statistical Area Level 3 (N=327)

We then ranked ASR PPH for each SA3 in descending order nationally, producing ten national ranked decile groups (noting Deciles 1, 2 and 10 comprised 32 SA3s each and the remaining seven comprised 33 SA3s each). Table 1 presents the number of SA3s in each decile and descriptive statistics including the ERP affected in each decile. Decile 1 is the group of 32 SA3s with the lowest ASR PPH values thus reflecting the highest functioning foundation of primary health care system performance while Decile 10 is the group of 32 SA3s with the highest ASR PPH values reflecting the poorest functioning foundation. Distribution of ASR PPH values was wider for SA3s in Decile 9 and Decile 10, indicating greater heterogeneity in ASR PPHs amongst the SA3s with the poorest functioning foundation of primary health care. Further, some 3.7 million people reside in SA3s assigned through their ASR PPH value to the worst two deciles (Table 1).

**Table 1:**
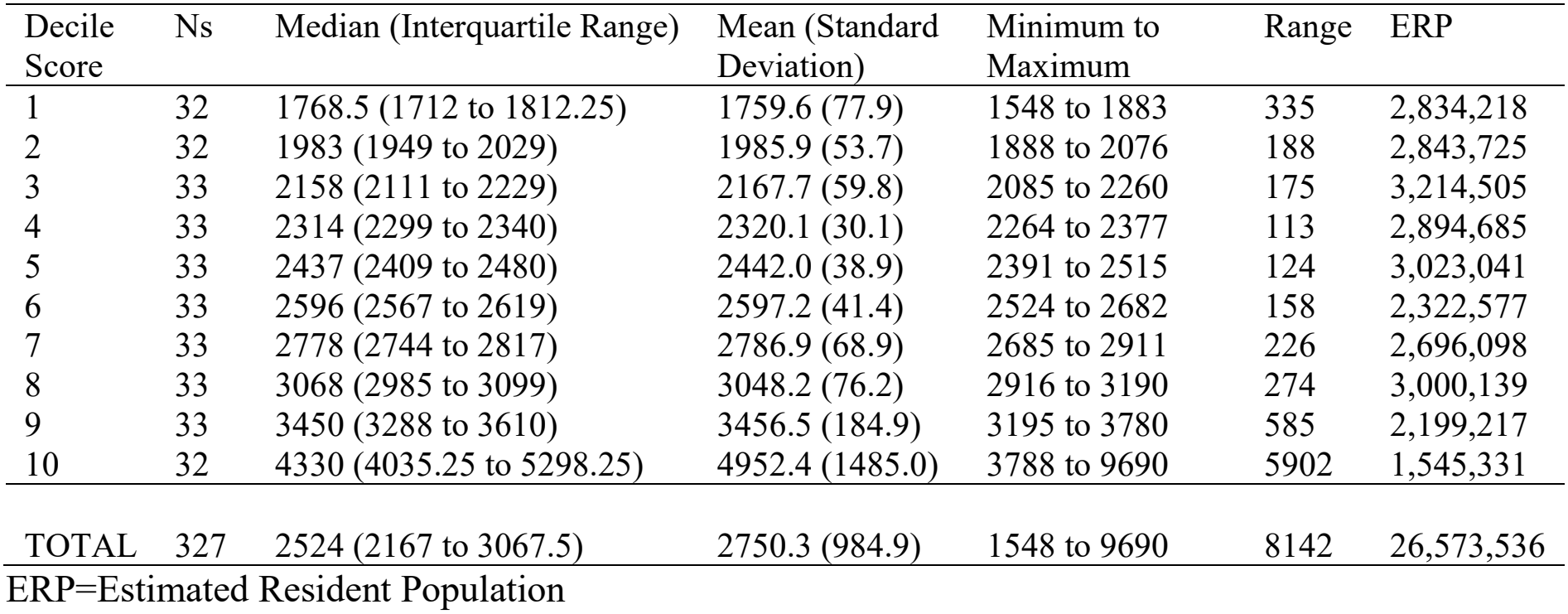
Range of ASR PPH values by Decile Score.

| Decile Score | Ns | Median (Interquartile Range) | Mean (Standard Deviation) | Minimum to Maximum | Range | ERP |
|---|---|---|---|---|---|---|
| 1 | 32 | 1768.5 (1712 to 1812.25) | 1759.6 (77.9) | 1548 to 1883 | 335 | 2,834,218 |
| 2 | 32 | 1983 (1949 to 2029) | 1985.9 (53.7) | 1888 to 2076 | 188 | 2,843,725 |
| 3 | 33 | 2158 (2111 to 2229) | 2167.7 (59.8) | 2085 to 2260 | 175 | 3,214,505 |
| 4 | 33 | 2314 (2299 to 2340) | 2320.1 (30.1) | 2264 to 2377 | 113 | 2,894,685 |
| 5 | 33 | 2437 (2409 to 2480) | 2442.0 (38.9) | 2391 to 2515 | 124 | 3,023,041 |
| 6 | 33 | 2596 (2567 to 2619) | 2597.2 (41.4) | 2524 to 2682 | 158 | 2,322,577 |
| 7 | 33 | 2778 (2744 to 2817) | 2786.9 (68.9) | 2685 to 2911 | 226 | 2,696,098 |
| 8 | 33 | 3068 (2985 to 3099) | 3048.2 (76.2) | 2916 to 3190 | 274 | 3,000,139 |
| 9 | 33 | 3450 (3288 to 3610) | 3456.5 (184.9) | 3195 to 3780 | 585 | 2,199,217 |
| 10 | 32 | 4330 (4035.25 to 5298.25) | 4952.4 (1485.0) | 3788 to 9690 | 5902 | 1,545,331 |
| TOTAL | 327 | 2524 (2167 to 3067.5) | 2750.3 (984.9) | 1548 to 9690 | 8142 | 26,573,536 |

ERP=Estimated Resident Population

### Jurisdictional and geographic distribution by ASR PPH ranked in national deciles

Table 2 shows that distribution of ASR PPHs at SA3 level categorised by national decile is unequal between jurisdictions. The majority (72%) of SA3s in NSW had values for ASR PPH within the fifth or lower national deciles. In contrast, almost 85% (69 out of 82) of SA3s in Queensland had ASR PPH values that placed them in the five highest national deciles. Four of the seven SA3s in the NT had ASR PPH values placing them in the worst national decile with the remainder falling within the 8th or 9th decile. Table 2 also shows where the median value for ASR PPHs for SA3s in each jurisdiction is located: for example, the median ASR PPH value for the NT is absolutely the poorest. Distribution of decile scores significantly differed by jurisdiction (Kruskal-Wallis χ^2^_(7_=102.99. p<0.0001).

**Table 2:** Distribution of SA3 decile ranks of age-standardised potentially preventable hospitalisation rates by state and territory.

|  | Decile (%) 1=Lowest ASR (ie better primary health care functioning) to 10=Highest ASR (worse primary health care functioning) |  |  |  |  |  |  |  |  |  |  |
| **Jurisdiction** | **1** | **2** | **3** | **4** | **5** | **6** | **7** | **8** | **9** | **10** | **Total SA3s** |
|---|---|---|---|---|---|---|---|---|---|---|---|
| ACT | 1 (14%) | 1 (14%) | 0 (0%) | 0 (0%) | 1 (14%) | 3 (43%)<sup>A</sup> | 0 (0%) | 1 (14%) | 0 (0%) | 0 (0%) | **7 (100%)** |
| NSW | 14 (16%) | 18 (20%) | 10 (11%) | 14 (16%)<sup>A</sup> | 8 (9%) | 10 (11%) | 6 (7%) | 5 (6%) | 3 (3%) | 1 (1%) | **89 (100%)** |
| WA | 6 (18%) | 6 (18%) | 5 (15%)<sup>A</sup> | 4 (12%) | 5 (15%) | 1 (3%) | 1 (3%) | 1 (3%) | 2 (6%) | 2 (6%) | **33 (100%)** |
| Tas | 4 (27%) | 0 (0%) | 3 (20%) | 0 (0%) | 1 (7%)<sup>A</sup> | 1 (7%) | 5 (33%) | 0 (0%) | 1 (7%) | 0 (0%) | **15 (100%)** |
| SA | 1 (4%) | 4 (14%) | 4 (14%) | 1 (4%) | 4 (14%)<sup>A</sup> | 6 (21%) | 3 (11%) | 3 (11%) | 1 (4%) | 1 (4%) | **28 (100%)** |
| Vic | 5 (8%) | 2 (3%) | 9 (14%) | 10 (15%) | 9 (14%)<sup>A</sup> | 6 (9%) | 8 (12%) | 9 (14%) | 5 (8%) | 3 (5%) | **66 (100%)** |
| QLD | 1 (1%) | 1 (1%) | 2 (2%) | 4 (5%) | 5 (6%) | 6 (7%) | 10 (12%) | 13 (16%)<sup>A</sup> | 19 (23%) | 21 (26%) | **82 (100%)** |
| NT | 0 (0%) | 0 (0%) | 0 (0%) | 0 (0%) | 0 (0%) | 0 (0%) | 0 (0%) | 1 (14%) | 2 (29%) | 4 (57%)<sup>A</sup> | **7 (100%)** |
| **Total** | **32** | **32** | **33** | **33** | **33** | **33** | **33** | **33** | **33** | **32** | **327** |

<sup>A</sup>Indicates the national decile category in which the median value for the jurisdiction lies.
Note: Row percentages may not add to 100% due to rounding.
The distribution of decile scores significantly differed by jurisdiction (Kruskal-Wallis χ<sup>2</sup><sub>(7)</sub>=102.99, p<0.0001).

Table 3 presents the distribution of ASR PPHs at SA3 level by national decile and geographical category. Similarly, the distribution of Decile rank scores significantly differed by geographical remoteness (Kruskal-Wallis χ^2^_(3)_=51.88. p<0.0001)(Table S4 presents precise values).

**Table 3:** Distribution of SA3 decile ranks of age-standardised potentially preventable hospitalisation rates by rurality.

|  |  | **Decile (%) 1=Lowest ASR (ie better primary health care functioning) to 10=Highest ASR (worse primary health care functioning)** |  |  |  |  |  |  |  |  |  |
| **Remoteness** <sup>A</sup> | **1** | **2** | **3** | **4** | **5** | **6** | **7** | **8** | **9** | **10** | **Total SA3s** <sup>B</sup> |
|---|---|---|---|---|---|---|---|---|---|---|---|
| **MAJOR CITY** | 26 (13.8) | 23 (12%) | 22 (12%) | 25 (13%)<sup>C</sup> | 20 (11%) | 20 (11%) | 19 (10%) | 16 (9%) | 12 (6%) | 6 (3%) | **189 (57.8%)** |
| **INNER REGIONAL** | 4 (5%) | 7 (9%) | 7 (9%) | 6 (8%) | 9 (11%) | 10 (13%)<sup>C</sup> | 8 (10%) | 8 (10%) | 12 (15%) | 8 (10%) | **79 (24.2%)** |
| **OUTER REGIONAL** | 2 (5%) | 1 (2%) | 4 (9%) | 2 (5%) | 4 (9%) | 3 (7%) | 6 (14%)<sup>C</sup> | 7 (16%) | 6 (14%) | 8 (19%) | **43 (13.1%** |
| **REMOTE/ VERY REMOTE** | 0 (0%) | 1 (6%) | 0 (0%) | 0 (0%) | 0 (0%) | 0 (0%) | 0 (0%) | 2 (13%) | 3 (19%) | 10 (63%)<sup>C</sup> | **16 (4.9%)** |
| **Total** | 32 | 32 | 33 | 33 | 33 | 33 | 33 | 33 | 33 | 32 | **327** |

<sup>A</sup>Percentages shown are row percents
<sup>B</sup>Percentages shown are column percents
<sup>C</sup>Indicates the national decile category in which the median value for the regions categorized by remoteness lies.
Note: Percentages may not add to 100% due to rounding.
Distribution of Decile rank scores significantly differed by geographical remoteness (Kruskal-Wallis χ<sup>2</sup><sub>(3)</sub>=51.88, p<0.0001).

### Interaction between jurisdiction and geographic category

Geographic categories are not equally distributed across jurisdictions (Table S5). For example, the ACT has no geographic category other than ‘Major Cities’ whereas neither Tasmania nor the Northern Territory has any SA3 so classified. We also note the percentages of Remote and Very Remote SA3s range from 2% for NSW (two out of 89) but 18% for WA (six out of 33) for example. ASR PPH are also heterogenous within geographic categories in all jurisdictions (Figure 2). As shown in Figure 2, there is less variation between jurisdictions when considering their SA3s categorized as ‘Major Cities’ but, by contrast, far greater heterogeneity is observed between jurisdictions for those SA3s classified as ‘Remote and Very Remote’. Figure 2 also visually conveys the findings in Table 2, namely that the ASR PPH is significantly higher for ‘Remote and Very Remote’ than for other geographic categories (Figure 2).

**Figure 2:**
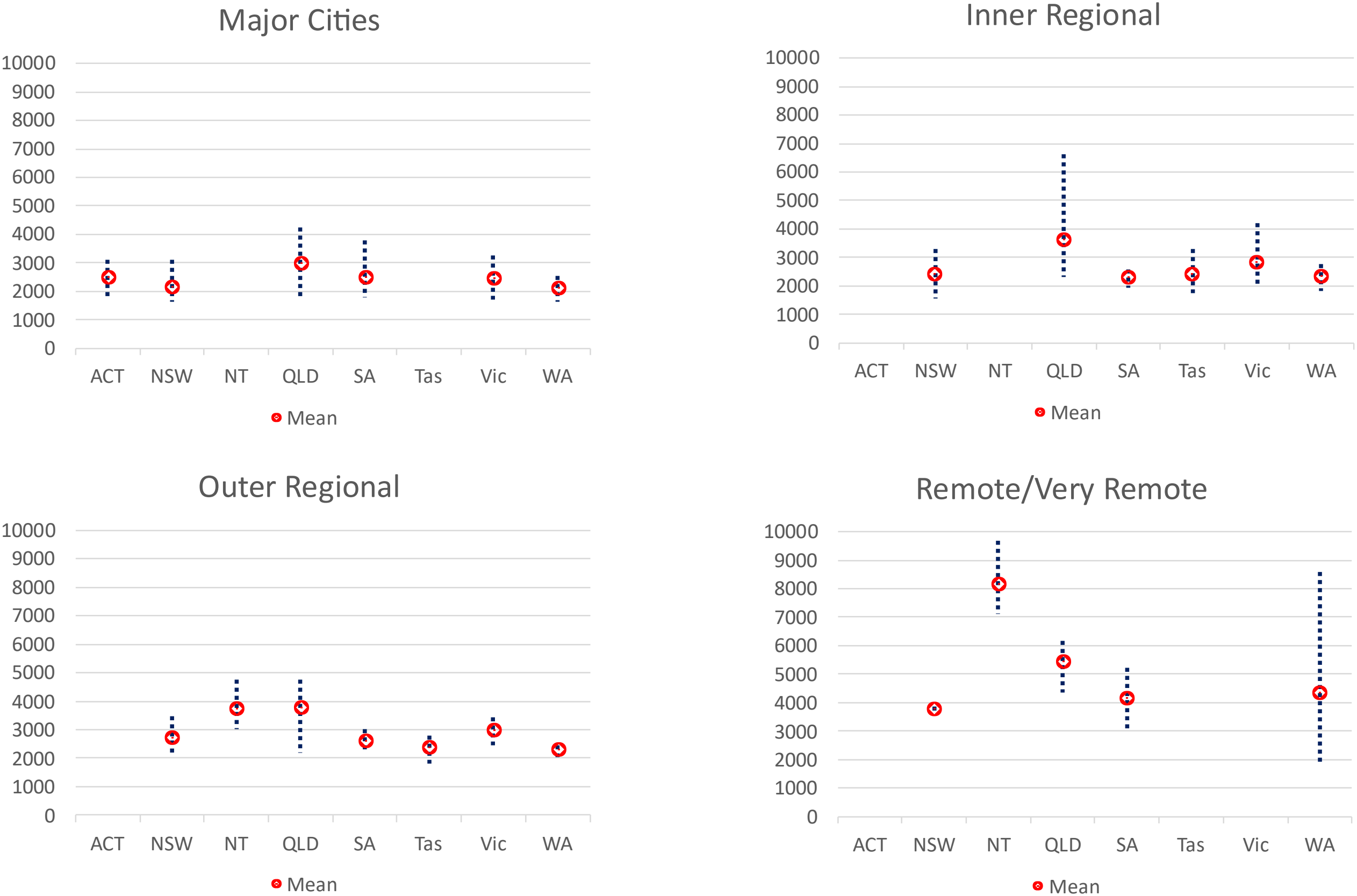
Mean and Range of Age Standardised rates of PPH by Jurisdiction, stratified by Remoteness.

## Discussion

As acknowledged in the 2026-2031 NHRA Addendum which is now in force, Australia has a complex health system with multiple funders and disconnected components.^2^ This NHRA Addendum has assigned responsibilities for primary health care to the Commonwealth. However, the affordable, sustainable and equitable health system envisaged in the NHRA will remain out of reach without universal access to effective primary health care.^9^ Our findings show ASR PPH rates are highly skewed across Australia and profoundly inequitable, suggesting that the necessary resources, workforce security and incentives have yet to be brought together by the Commonwealth.

For several millions of Australians in the lowest two deciles, access to primary health care is especially parlous. Yet functional primary health care not only holds rates of preventable hospitalisations in check: emerging international evidence using far larger datasets suggests mortality benefit.^10,11^ In response, Australia’s health leaders must negotiate a meaningful national mandate to effectively manage the inequitable gap in ASR PPH between the lowest and highest SA3 deciles. This could be progressed through key clauses of the NHRA Addendum such as Clause C29 and Clause F18 (b) which provide both opportunity and obligation (Box 2). That nine SA3s have ASR PPH values more than twice the median national value means that genuine equity for everyone in these locations for everyone will require significant resourcing. ASR PPH is also an ideal metric for monitoring. Better informed by this system-level indicator, local governments and health advocates would have greater leverage to secure Commonwealth action in addressing their concerns.^12^

### BOX 2: Key clauses in NHRA to mobilise Commonwealth stewardship

Clause C29

> *The Commonwealth, in consultation and collaboration with states and other key stakeholders, will ensure appropriate enablers and incentives are in place for the primary care system to work effectively. The Commonwealth will remain committed to Strengthening Medicare measures, and other commitments, to support all Australians to access services when and where they need them. The principles guiding primary care investments will include supporting continuity of healthcare in the community, prioritising early intervention and the prevention of avoidable hospitalisations. The Commonwealth will consider opportunities to reform primary care funding arrangements, as recommended in the Strengthening Medicare reviews, to support continuity of primary care services. This includes exploring new blended funding arrangements and arrangements to more effectively support primary care in rural and remote Australia.*

Clause F18 (b)*

> *Parties agree that the Commonwealth, in consultation with states, will lead development of a paper for Health Ministers’ Meeting (HMM) consideration by December 2026 that examines options to support better health equity in rural and remote areas. The paper to HMM may include options such as (b) trialling new payment approaches and innovative service models, potentially as a mechanism to address higher rates of potentially preventable hospitalisations in rural and remote areas through the Service Model and Funding Reform funding stream to commence 1 July 2027.*

* Minor editing for ease of reading

Methodologically, AIHW datasets are highly regarded and the reporting of ASR PPH by AIHW as a measure with which to assess the quality and performance of primary health care is longstanding. While hospital coding for individual hospital admissions may vary between hospitals, this is unlikely to occur at a frequency or bias to undermine confidence in secondary use of these hospital data. We are further reassured by mandatory standards for data quality given that this coding is the prerequisite for hospital funding.^13^ This dataset is limited in geographic granularity (not available at SA2 or lower level) and currency (although made available in February, 2026, the data were already more than 12 months’ old) but these features are outweighed by public accessibility.

## Conclusion

Commonwealth stewardship of primary health care is wanting. Inequity in primary health care at local level creates pressure on the costliest component of the health system already under strain, namely hospitals which are the responsibility of States and Territories. If primary health care is neither accessible nor affordable, people have nowhere else to go. Rectification through systems reform should not be postponed. All First Ministers who signed the NHRA Addendum in February 2026 now have levers to drive more effective Commonwealth investment to reduce inequitable ASR PPHs across the country.

## Author Statements

### Data availability

The data that support this study are available from the Australian Institute of Health and Welfare at https://www.aihw.gov.au/reports/primary-health-care/potentially-preventable-hospitalisations-2017-2024/data

## SUPPLEMENTARY TABLES

**Table S1.** SA3s with missing ASR PPHs for FY 2023-2024 due to AIHW suppression rules.

| SA3 Names | State |
|---|---|
| Illawarra Catchment Reserve | NSW |
| Lord Howe Island | NSW |
| Blue Mountains South | NSW |
| Barkly | NT |
| East Arnhem | NT |
| Canberra East | ACT |
| Molonglo | ACT |
| Uriarra-Namadgi | ACT |
| West Pilbara | WA |

**Table S2.**
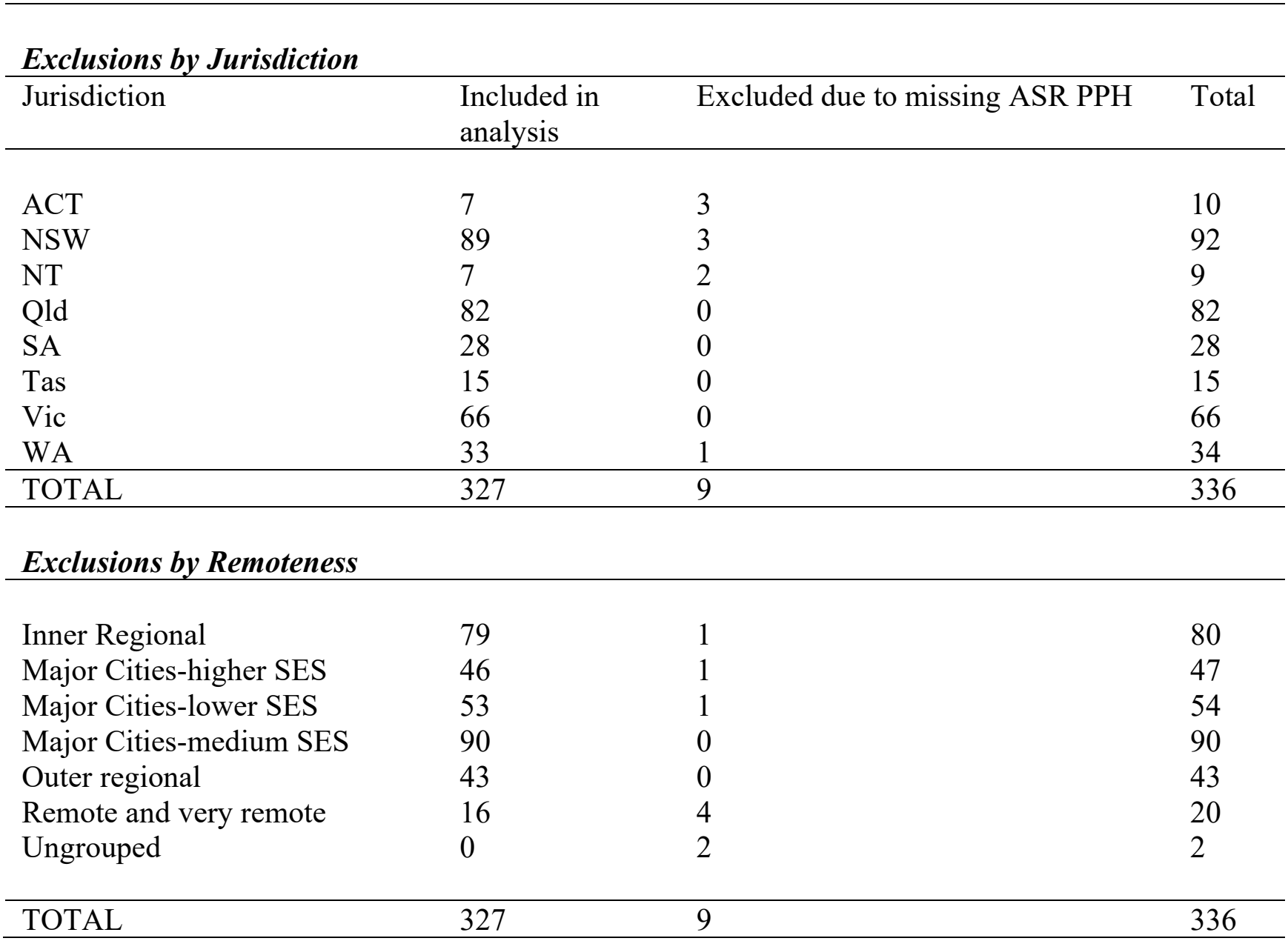
Selection of SA3s by state and remoteness FY 2023-2024.

| ***Exclusions by Jurisdiction*** |  |  |  |
| Jurisdiction | Included in analysis | Excluded due to missing ASR PPH | Total |
|---|---|---|---|
| ACT | 7 | 3 | 10 |
| NSW | 89 | 3 | 92 |
| NT | 7 | 2 | 9 |
| Qld | 82 | 0 | 82 |
| SA | 28 | 0 | 28 |
| Tas | 15 | 0 | 15 |
| Vic | 66 | 0 | 66 |
| WA | 33 | 1 | 34 |
| TOTAL | 327 | 9 | 336 |
| ***Exclusions by Remoteness*** |  |  |  |
| Inner Regional | 79 | 1 | 80 |
| Major Cities-higher SES | 46 | 1 | 47 |
| Major Cities-lower SES | 53 | 1 | 54 |
| Major Cities-medium SES | 90 | 0 | 90 |
| Outer regional | 43 | 0 | 43 |
| Remote and very remote | 16 | 4 | 20 |
| Ungrouped | 0 | 2 | 2 |
| TOTAL | 327 | 9 | 336 |

**Table S3.**
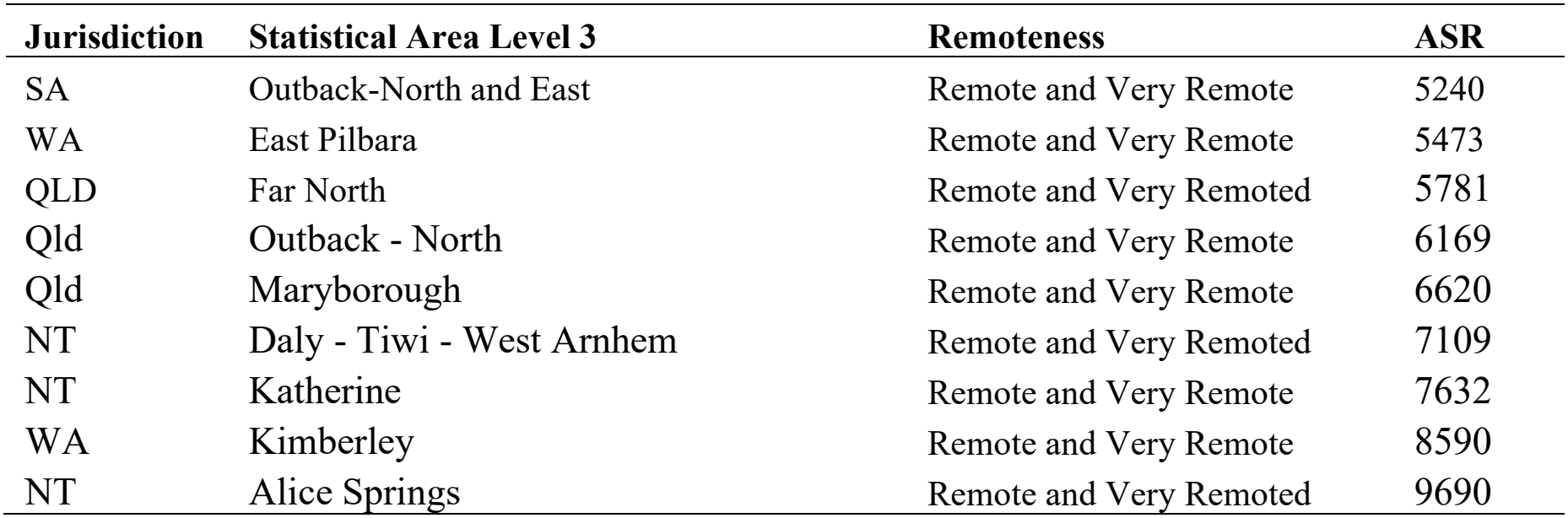
SA3s with ASR PPH at least twice the median national value (2600 per 100,000)

| **Jurisdiction** | **Statistical Area Level 3** | **Remoteness** | **ASR** |
|---|---|---|---|
| SA | Outback-North and East | Remote and Very Remote | 5240 |
| WA | East Pilbara | Remote and Very Remote | 5473 |
| QLD | Far North | Remote and Very Remoted | 5781 |
| Qld | Outback - North | Remote and Very Remote | 6169 |
| Qld | Maryborough | Remote and Very Remote | 6620 |
| NT | Daly - Tiwi - West Arnhem | Remote and Very Remoted | 7109 |
| NT | Katherine | Remote and Very Remote | 7632 |
| WA | Kimberley | Remote and Very Remote | 8590 |
| NT | Alice Springs | Remote and Very Remoted | 9690 |

**Table S4:** Estimated Resident Population (ERP) by Decile Rank.

| Decile Rank 1=Lowest PPH to 10=Highest PPH | Estimated Resident Population (ERP) | Percentage (ERP/Total ERP) |
|---|---|---|
| 1 | 2,834,218 | 10.7% |
| 2 | 2,843,725 | 10.7% |
| 3 | 3,214,505 | 12.1% |
| 4 | 2,894,685 | 10.9% |
| 5 | 3,023,041 | 11.4% |
| 6 | 2,322,577 | 8.7% |
| 7 | 2,696,098 | 10.1% |
| 8 | 3,000,139 | 11.3% |
| 9 | 2,199,217 | 8.3% |
| 10 | 1,545,331 | 5.8% |
| TOTAL ERP | 26,573,536 |  |

**Table S5:**
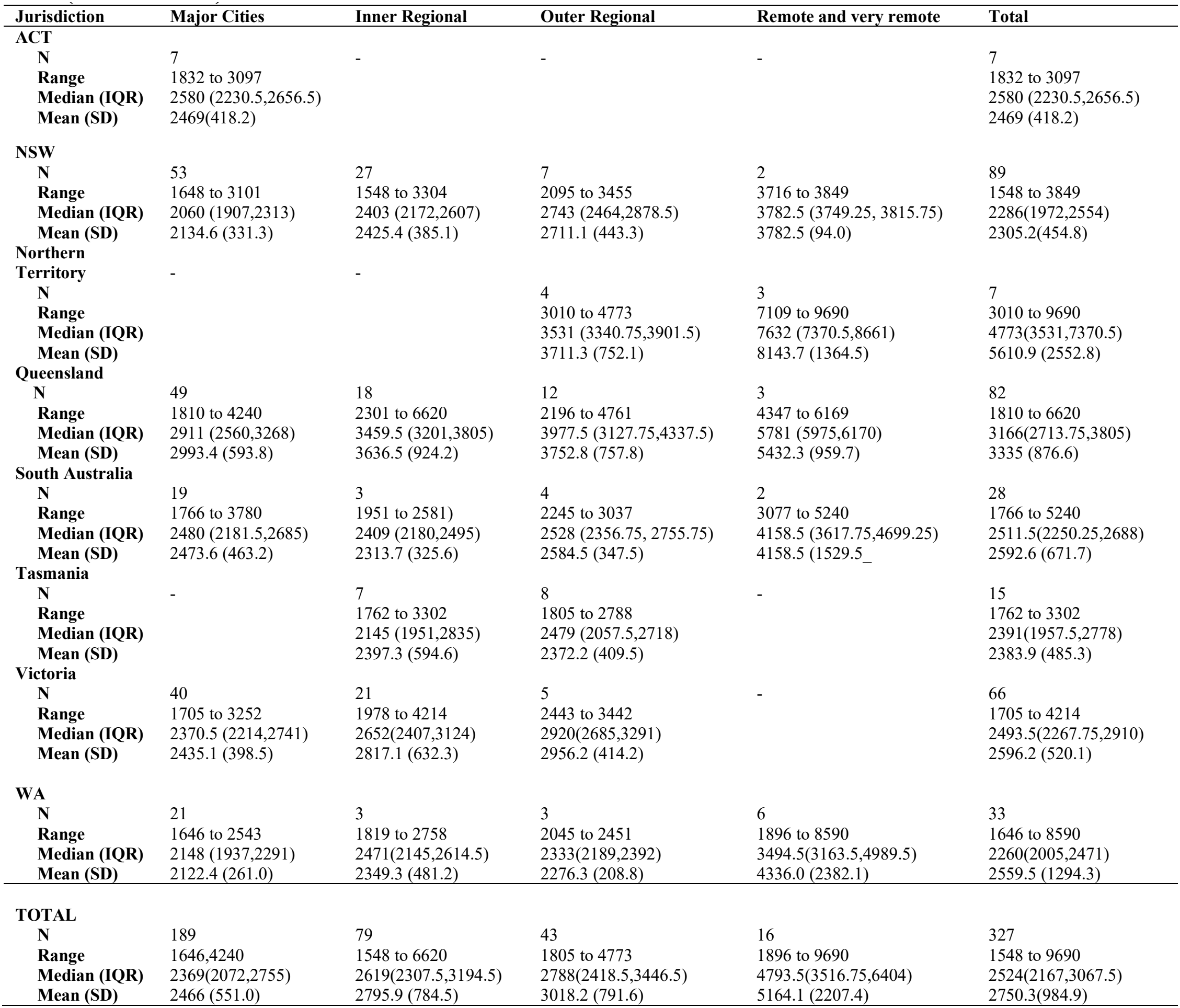
Descriptive statistics for ASR PPH rates per 100,000 by Jurisdiction and Remoteness (FY 2023-2024)

| **Jurisdiction** | **Major Cities** | **Inner Regional** | **Outer Regional** | **Remote and very remote** | **Total** |
|---|---|---|---|---|---|
| **ACT** |  |  |  |  |  |
| **N** | 7 | - | - | - | 7 |
| **Range** | 1832 to 3097 |  |  |  | 1832 to 3097 |
| **Median (IQR)** | 2580 (2230.5,2656.5) |  |  |  | 2580 (2230.5,2656.5) |
| **Mean (SD)** | 2469(418.2) |  |  |  | 2469 (418.2) |
| **NSW** |  |  |  |  |  |
| **N** | 53 | 27 | 7 | 2 | 89 |
| **Range** | 1648 to 3101 | 1548 to 3304 | 2095 to 3455 | 3716 to 3849 | 1548 to 3849 |
| **Median (IQR)** | 2060 (1907,2313) | 2403 (2172,2607) | 2743 (2464,2878.5) | 3782.5 (3749.25, 3815.75) | 2286(1972,2554) |
| **Mean (SD)** | 2134.6 (331.3) | 2425.4 (385.1) | 2711.1 (443.3) | 3782.5 (94.0) | 2305.2(454.8) |
| **Northern Territory** | - | - |  |  |  |
| **N** |  |  | 4 | 3 | 7 |
| **Range** |  |  | 3010 to 4773 | 7109 to 9690 | 3010 to 9690 |
| **Median (IQR)** |  |  | 3531 (3340.75,3901.5) | 7632 (7370.5,8661) | 4773(3531,7370.5) |
| **Mean (SD)** |  |  | 3711.3 (752.1) | 8143.7 (1364.5) | 5610.9 (2552.8) |
| **Queensland** |  |  |  |  |  |
| **N** | 49 | 18 | 12 | 3 | 82 |
| **Range** | 1810 to 4240 | 2301 to 6620 | 2196 to 4761 | 4347 to 6169 | 1810 to 6620 |
| **Median (IQR)** | 2911 (2560,3268) | 3459.5 (3201,3805) | 3977.5 (3127.75,4337.5) | 5781 (5975,6170) | 3166(2713.75,3805) |
| **Mean (SD)** | 2993.4 (593.8) | 3636.5 (924.2) | 3752.8 (757.8) | 5432.3 (959.7) | 3335 (876.6) |
| **South Australia** |  |  |  |  |  |
| **N** | 19 | 3 | 4 | 2 | 28 |
| **Range** | 1766 to 3780 | 1951 to 2581) | 2245 to 3037 | 3077 to 5240 | 1766 to 5240 |
| **Median (IQR)** | 2480 (2181.5,2685) | 2409 (2180,2495) | 2528 (2356.75, 2755.75) | 4158.5 (3617.75,4699.25) | 2511.5(2250.25,2688) |
| **Mean (SD)** | 2473.6 (463.2) | 2313.7 (325.6) | 2584.5 (347.5) | 4158.5 (1529.5_ | 2592.6 (671.7) |
| **Tasmania** |  |  |  |  |  |
| **N** | - | 7 | 8 | - | 15 |
| **Range** |  | 1762 to 3302 | 1805 to 2788 |  | 1762 to 3302 |
| **Median (IQR)** |  | 2145 (1951,2835) | 2479 (2057.5,2718) |  | 2391(1957.5,2778) |
| **Mean (SD)** |  | 2397.3 (594.6) | 2372.2 (409.5) |  | 2383.9 (485.3) |
| **Victoria** |  |  |  |  |  |
| **N** | 40 | 21 | 5 | - | 66 |
| **Range** | 1705 to 3252 | 1978 to 4214 | 2443 to 3442 |  | 1705 to 4214 |
| **Median (IQR)** | 2370.5 (2214,2741) | 2652(2407,3124) | 2920(2685,3291) |  | 2493.5(2267.75,2910) |
| **Mean (SD)** | 2435.1 (398.5) | 2817.1 (632.3) | 2956.2 (414.2) |  | 2596.2 (520.1) |
| **WA** |  |  |  |  |  |
| **N** | 21 | 3 | 3 | 6 | 33 |
| **Range** | 1646 to 2543 | 1819 to 2758 | 2045 to 2451 | 1896 to 8590 | 1646 to 8590 |
| **Median (IQR)** | 2148 (1937,2291) | 2471(2145,2614.5) | 2333(2189,2392) | 3494.5(3163.5,4989.5) | 2260(2005,2471) |
| **Mean (SD)** | 2122.4 (261.0) | 2349.3 (481.2) | 2276.3 (208.8) | 4336.0 (2382.1) | 2559.5 (1294.3) |
| **TOTAL** |  |  |  |  |  |
| **N** | 189 | 79 | 43 | 16 | 327 |
| **Range** | 1646,4240 | 1548 to 6620 | 1805 to 4773 | 1896 to 9690 | 1548 to 9690 |
| **Median (IQR)** | 2369(2072,2755) | 2619(2307.5,3194.5) | 2788(2418.5,3446.5) | 4793.5(3516.75,6404) | 2524(2167,3067.5) |
| **Mean (SD)** | 2466 (551.0) | 2795.9 (784.5) | 3018.2 (791.6) | 5164.1 (2207.4) | 2750.3(984.9) |

**APPENDIX:** SA3s with highest Age Standardised Rates (ASRs) for PPH during the 23/24FY (Decile Score 10, n=32)

| **State** | **SA3 Name** | **SA3 Geographical Remoteness** | **ASR** |
|---|---|---|---|
| Vic | Baw Baw | Inner regional | 3788 |
| Qld | Darling Downs - East | Inner regional | 3818 |
| NSW | Broken Hill and Far West | Remote and very remote | 3849 |
| Vic | Latrobe Valley | Inner regional | 3871 |
| Qld | Biloela | Outer regional | 3887 |
| Qld | Loganlea - Carbrook | Major cities - lower socioeconomic areas | 3931 |
| Qld | Granite Belt | Inner regional | 3962 |
| Qld | Bundaberg | Inner regional | 3979 |
| Qld | Springwood - Kingston | Major cities - lower socioeconomic areas | 4054 |
| Qld | Darling Downs (West) - Maranoa | Outer regional | 4068 |
| Qld | Beenleigh | Major cities - lower socioeconomic areas | 4111 |
| Qld | Browns Plains | Major cities - lower socioeconomic areas | 4188 |
| Vic | Campaspe | Inner regional | 4214 |
| Qld | Caboolture | Major cities - lower socioeconomic areas | 4235 |
| Qld | Ipswich Inner | Major cities - lower socioeconomic areas | 4240 |
| Qld | Port Douglas - Daintree | Outer regional | 4324 |
| Qld | Tablelands (East) - Kuranda | Outer regional | 4336 |
| Qld | Charters Towers - Ayr - Ingham | Outer regional | 4342 |
| Qld | Outback - South | Remote and very remote | 4347 |
| Qld | Central Highlands (Qld) | Outer regional | 4382 |
| Qld | Hervey Bay | Inner regional | 4713 |
| Qld | Innisfail - Cassowary Coast | Outer regional | 4761 |
| NT | Palmerston | Outer regional | 4773 |
| SA | Outback - North and East | Remote and very remote | 5240 |
| WA | East Pilbara | Remote and very remote | 5473 |
| Qld | Far North | Remote and very remote | 5781 |
| Qld | Outback - North | Remote and very remote | 6169 |
| Qld | Maryborough | Inner regional | 6620 |
| NT | Daly - Tiwi - West Arnhem | Remote and very remote | 7109 |
| NT | Katherine | Remote and very remote | 7632 |
| WA | Kimberley | Remote and very remote | 8590 |
| NT | Alice Springs | Remote and very remote | 9690 |

**APPENDIX:** SA3s with lowest Age standardized Rates (ASRs) for PPH during the 23/24FY (Decile Score 1, n=32)

| **State** | **SA3 Name** | **Geographical Remoteness** | **ASR** |
|---|---|---|---|
| NSW | Southern Highlands | Inner regional | 1548 |
| WA | Cottesloe - Claremont | Major cities - higher socioeconomic areas | 1646 |
| NSW | Canada Bay | Major cities - medium socioeconomic areas | 1648 |
| NSW | Chatswood - Lane Cove | Major cities - higher socioeconomic areas | 1650 |
| NSW | Pennant Hills - Epping | Major cities - higher socioeconomic areas | 1655 |
| NSW | North Sydney - Mosman | Major cities - higher socioeconomic areas | 1683 |
| Vic | Whitehorse - West | Major cities - medium socioeconomic areas | 1705 |
| Vic | Manningham - East | Major cities - higher socioeconomic areas | 1706 |
| WA | Canning | Major cities - medium socioeconomic areas | 1714 |
| WA | Melville | Major cities - higher socioeconomic areas | 1716 |
| NSW | Baulkham Hills | Major cities - higher socioeconomic areas | 1732 |
| NSW | Manly | Major cities - higher socioeconomic areas | 1738 |
| Vic | Manningham - West | Major cities - medium socioeconomic areas | 1738 |
| Tas | Hobart Inner | Inner regional | 1762 |
| Vic | Boroondara | Major cities - higher socioeconomic areas | 1763 |
| SA | Adelaide Hills | Major cities - medium socioeconomic areas | 1766 |
| NSW | Strathfield - Burwood - Ashfield | Major cities - medium socioeconomic areas | 1771 |
| NSW | Ryde - Hunters Hill | Major cities - medium socioeconomic areas | 1779 |
| NSW | Pittwater | Major cities - higher socioeconomic areas | 1786 |
| NSW | Warringah | Major cities - higher socioeconomic areas | 1793 |
| Tas | Hobart - South and West | Inner regional | 1797 |
| Tas | South East Coast | Outer regional | 1805 |
| Qld | Sherwood - Indooroopilly | Major cities - higher socioeconomic areas | 1810 |
| Tas | Huon - Bruny Island | Outer regional | 1810 |
| WA | Augusta - Margaret River - Busselton | Inner regional | 1819 |
| WA | South Perth | Major cities - medium socioeconomic areas | 1824 |
| ACT | North Canberra | Major cities - higher socioeconomic areas | 1832 |
| NSW | Rouse Hill - McGraths Hill | Major cities - higher socioeconomic areas | 1843 |
| Vic | Whitehorse - East | Major cities - medium socioeconomic areas | 1853 |
| NSW | Carlingford | Major cities - medium socioeconomic areas | 1863 |
| NSW | Ku-ring-gai | Major cities - higher socioeconomic areas | 1870 |
| WA | Joondalup | Major cities - medium socioeconomic areas | 1883 |

